# A Federated Question Answering System for Harnessing Distributed Telehealth Case Data

**DOI:** 10.64898/2026.12.03.26369460

**Authors:** Parthaw Goswami, Erfan Zareei, Svara Narain, Dima Dandachi, Mirna Becevic, Praveen Rao

**Author notes:** Corresponding Author: Praveen Rao, PhD, 225 Naka Hall, University of Missouri, Columbia, MO 65201. https://www.whitehouse.gov/presidential-actions/2026/09/inaugurating-the-era-of-super-intelligence/.

## Abstract

**Objective:** Case data used in telehealth mentoring programs exist in silos, preventing data-driven knowledge discovery across a large cohort of patients. To enable data integration across heterogeneous clinical sources, schema mapping to a standardized common data model (CDM) is the first step. Using federated learning, a question answering (QA) system can be trained in a privacy-preserving manner. This work investigates how schema mapping can be performed for data harmonization followed by federated learning to answer clinical questions across distributed telehealth case data.

**Methods:** We developed and evaluated a federated QA system on Extension for Community Healthcare Outcomes (ECHO) case forms. We developed X-Map, a Retrieval-Augmented Generation (RAG) framework combining MedGemma with a curated medical knowledge base to map attributes from ECHO case forms to the Observational Medical Outcomes Partnership (OMOP) CDM. Mappings were validated independently by domain experts. We generated 5,099 template-based question-answer pairs (88 templates, 12 categories) and fine-tuned MedGemma with Low-Rank Adaptation (LoRA) under decentralized federated learning. We evaluated the QA performance of MedGemma trained in a federated manner on (a) X-Map-generated OMOP tables from ECHO case forms and (b) raw text data in these forms.

**Results:** Across twelve disease domains and 597 ECHO case forms, X-Map achieved schema-mapping F1 of 0.778-0.949, outperforming LLMatch, Matchmaker, and ReMatch. In the QA tasks, a federated fine-tuned MedGemma on OMOP-standardized tables achieved better performance than a federated fine-tuned MedGemma on raw ECHO case data. On a 4-node cluster, MedGemma’s ROUGE-1 rose from 0.1141 to 0.7884, hallucination rate fell from 0.843 to 0.164, and BERTScore F1 rose from 0.791 to 0.955.

**Conclusion:** RAG-based schema-mapping improves federated QA performance, reducing hallucination risk and enabling data-driven knowledge discovery over distributed telehealth case data.

## INTRODUCTION, BACKGROUND AND SIGNIFICANCE

Case data collected in telehealth mentoring programs such as Project ECHO (Extension for Community Healthcare Outcomes) are stored at many independent sites, creating silos that prevent data-driven knowledge discovery. Federated learning (FL) can enable privacy-preserving question-answering (QA) across sites using Super Intelligence (SI)^1^ models. Clinicians can pose queries in natural language across the distributed case data without the actual data leaving any site. A key step in this process is schema matching, which involves integrating the underlying case data. This requires the establishment of semantic correspondences between site-specific attributes in disparate database schemas, typically to a standardized common data model (CDM) such as the Observational Medical Outcomes Partnership (OMOP) CDM. As a result, a single federated model can be trained meaningfully across sites on standardized data. Although the value of harmonization is well-established, manual mapping remains a bottleneck, requiring substantial domain expertise and hundreds of hours for moderately complex schemas.[1]

The emergence of large language models (LLMs) has prompted growing interest in automating schema matching. Early machine learning methods such as SMAT depended on large amounts of labeled training data, rarely available in clinical settings.[2] More recent work has moved toward zero-shot and few-shot paradigms. ReMatch introduced retrieval-augmented generation (RAG) to schema matching, using semantic similarity to shortlist candidates before LLM-based selection.[3] LLMatch adopted a modular three-stage pipeline (schema preparation, table selection, and column matching) augmented with Rollup and Drilldown techniques to handle multi-table schemas.[1] Matchmaker advanced the field further through a self-improving, compositional architecture that combines candidate generation with confidence scoring.[4] Collectively, these approaches showed that decomposing the matching problem and incorporating retrieval mechanisms significantly improved accuracy and scalability over direct LLM prompting.

Despite these advances, three gaps persist for real-world telehealth data-driven knowledge discovery. First, general-purpose LLMs lack intrinsic familiarity with medical ontologies, clinical terminology, and the contextual norms embedded in healthcare data.[5–7] This creates a risk of mappings that appear semantically plausible but clinically incorrect. Second, existing systems provide no explanation for their predictions, limiting adoption where verifiability and error correction are not optional. Third, no prior work has tested whether LLM-generated schema mappings actually improve subsequent clinical machine-learning tasks relative to using unmapped source data directly in federated deployments. Poorly harmonized data at any single site in FL can degrade a model’s performance.

Our work addresses these limitations in the context of ECHO programs, which connects specialists with community-based providers through tele-mentoring and generates rich but heterogeneous case-presentation data across multiple disease domains.[8–11] Because this data originates from narrative case discussions rather than conventional electronic health records, it creates unique schema matching challenges that simultaneously demand medical domain knowledge and interpretable reasoning.

Our work introduces X-Map (E**X**plainable Schema **Map**ping) for schema matching on telehealth case data by deeply integrating a RAG pipeline,[12,13] and replacing general-purpose LLMs with MedGemma,[14] a model pre-trained on biomedical literature and clinical text. A preliminary version of this work published in 2026 IEEE/ACM CHASE Conference.[45] As a result, every prediction is grounded in retrieved OMOP documentation and accompanied by a natural language explanation. For evaluating the efficacy of X-Map, we consider twelve ECHO disease domains (Cardiovascular, Foster Care, Hypertension, Suicide Prevention, Developmental Disability, Adult Psych, Autism, Dementia, Hepatitis C, HIV, Opioid Use Disorder, and Vaping Tobacco Nicotine) in a zero-shot setting. Next, we use X-Map’s OMOP-standardized output to build a federated question-answering (QA) system. MedGemma is fine-tuned under a decentralized FL framework directly on the harmonized OMOP tables, enabling multiple telehealth sites to contribute to a shared clinical QA Super Intelligence model without any raw patient data leaving its originating site. We compare this federated QA system against MedGemma, which is fine-tuned on the original raw ECHO text data. The goal is to demonstrate that schema mapping is a necessary first step to enabling reliable federated data-driven knowledge discovery.

Our key contributions are fourfold: (1) a federated QA system that enables distributed telehealth sites answer clinical questions across siloed case data while preserving patient privacy; (2) X-Map, the first schema matching framework for mapping telehealth case data to OMOP CDM using a medically specialized LLM with an explainable RAG architecture; (3) evidence that X-map’s mapping accuracy generalizes across twelve ECHO disease domains and its explanations enable efficient human-in-the-loop validation; and (4) a proof-of-concept that OMOP-standardized data yields a substantially more accurate, less hallucinated federated QA model than using raw case-form text, demonstrating the benefit of schema mapping for FL.

## MATERIALS AND METHODS

### System Overview

FL for Clinical QA: The overall system architecture is organized around federated learning (FL) as the integral, top-level framework (see Figure 1). Multiple telehealth sites each hold their own ECHO case data locally and a single shared clinical question-answering (QA) model is trained across all sites by exchanging only model updates rather than raw patient records. Schema mapping is the data-harmonization component nested within this FL architecture. Before a site’s case data can contribute to the shared QA model, it must first be converted into the common representation (OMOP CDM). X-Map (described below) performs this schema mapping steps and Figure 2 represents the X-Map’s internal architecture. The federated training procedure built on top of X-Map’s output is described in the subsections that follow.

**Figure 1.**
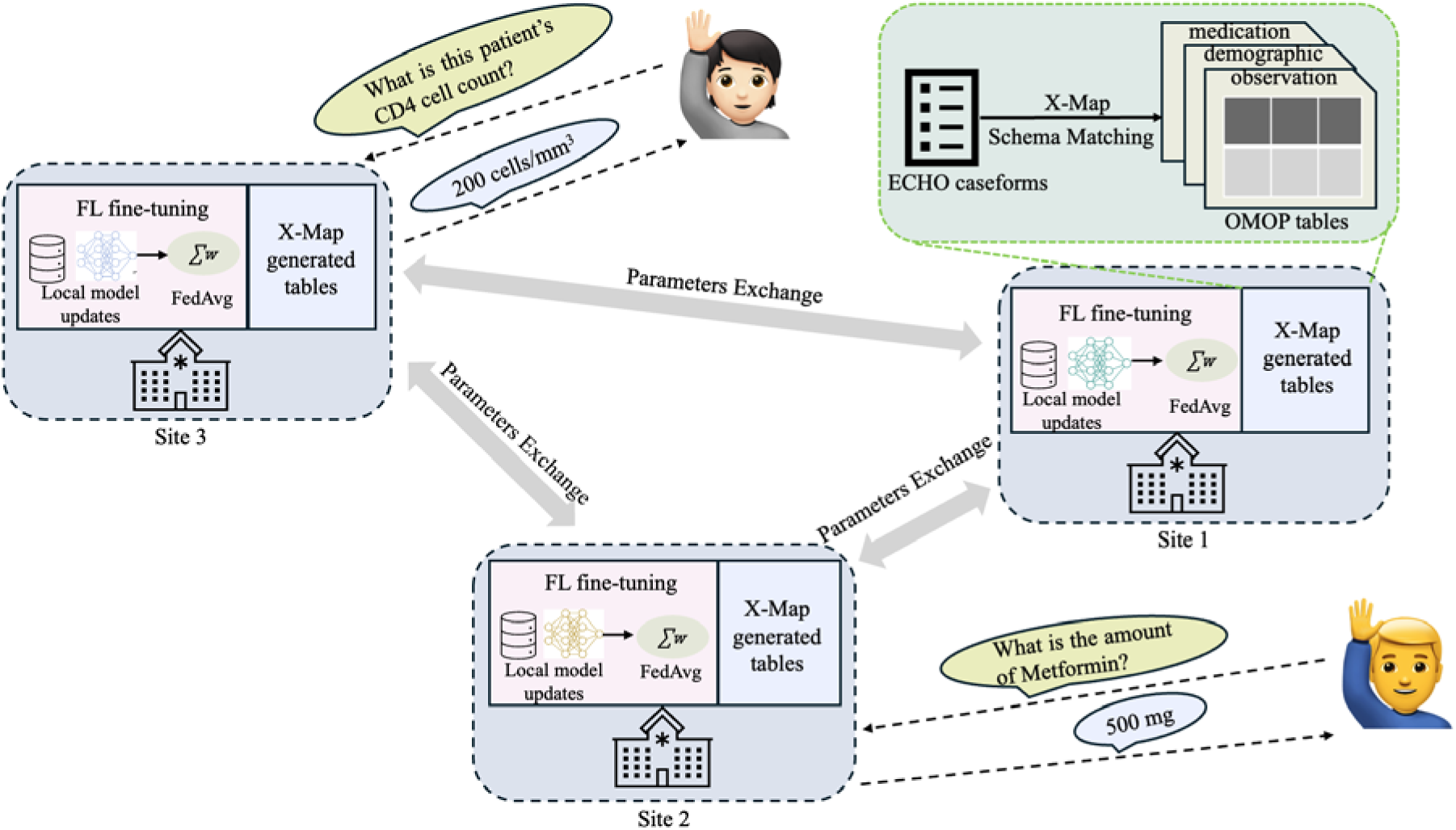
Overview of the federated learning architecture for privacy-preserving clinical question answering across distributed telehealth sites. Schema Mapping: X-Map builds on the integral architecture that divides schema matching into candidate generation, refinement, and confidence scoring. In this modular structure, we used MedGemma as the base language model for clinical data, a domain-specific LLM with pre-training on biomedical corpora. All predictions are grounded through a RAG pipeline that retrieves relevant OMOP schema documentation at inference time, producing both a ranked mapping and a natural language explanation for each prediction. Every mapping decision can be traced back to specific retrieved evidence, enabling domain experts to inspect and audit the reasoning chain (see Figure 2).

**Figure 2.**
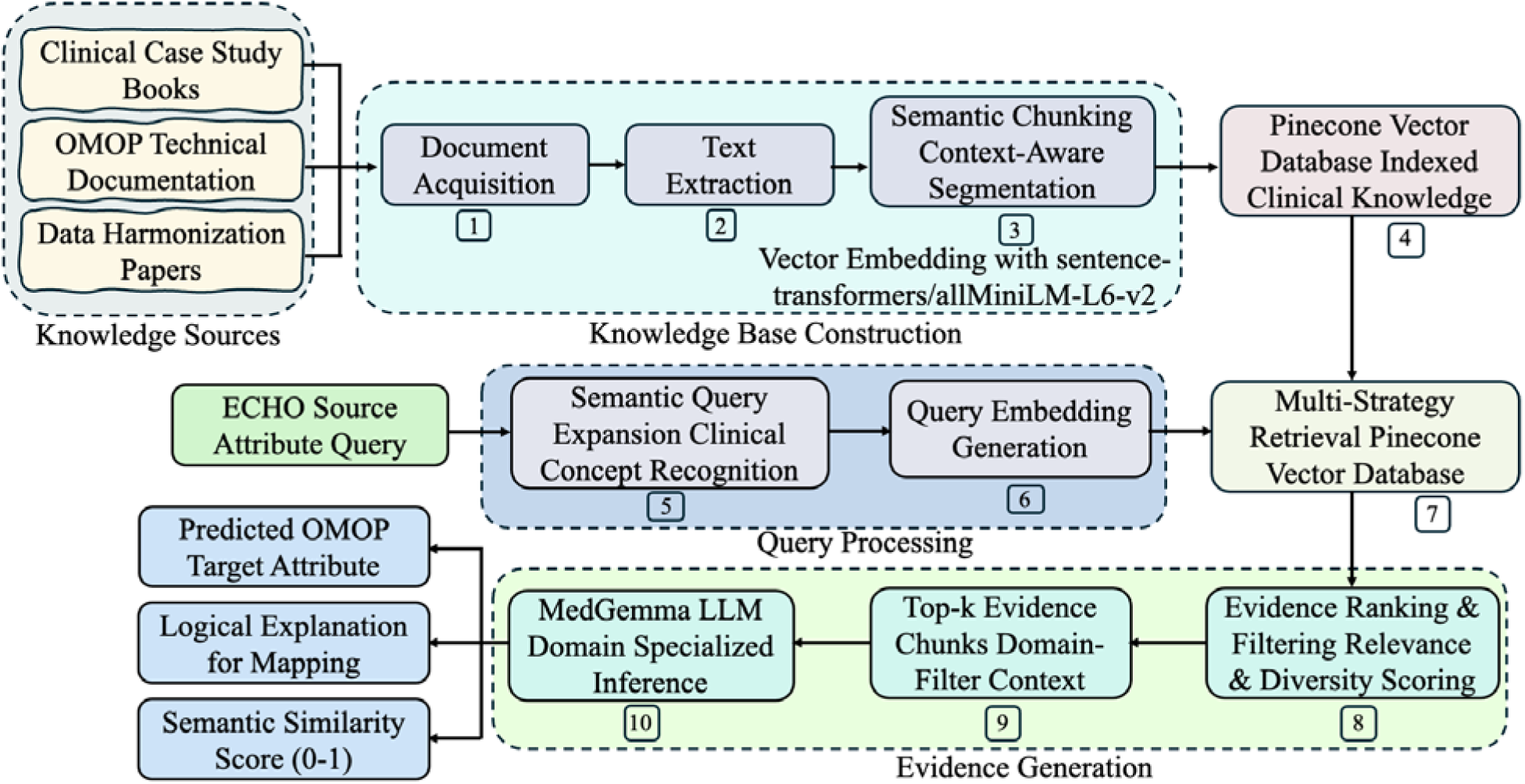
Overview of the X-Map framework for explainable schema mapping. Source attributes from ECHO clinical case forms are embedded, matched against a curated medical knowledge base via vector retrieval, and passed to MedGemma with retrieved OMOP documentation as context. The model returns the top-ranked target attribute, a semantic similarity score, and a natural language explanation.

### Knowledge Base Construction

We assembled a knowledge base from three primary sources: (1) clinical case study materials covering the twelve target disease domains;[15–19] (2) peer-reviewed literature on OMOP CDM conversions and clinical data harmonization;[20–27] and (3) technical documentation describing OMOP table structures, attribute descriptions, and relational semantics.[28,29] These documents were acquired (Step 1) and their text extracted (Step 2) using the pyPDF library; extracted text was segmented into semantically coherent chunks using a context-aware sentence-transformer approach (Step 3), balancing the need for sufficient contextual information against LLM token-length constraints.[30] All chunks were converted to high-dimensional vector representations using HuggingFaceEmbeddings sentence-transformers (all-MiniLM-L6-v2),[31] and the resulting embeddings were indexed in a Pinecone vector database[32] (Step 4) to support efficient approximate nearest neighbor search for low-latency retrieval at inference time. This modular design allows new clinical guidelines or updated OMOP documentation to be incorporated without retraining the LLM.

### RAG and MedGemma

MedGemma was selected for its specialized pre-training on biomedical corpora, including PubMed articles, clinical notes, and medical textbooks;[14] giving it pre-existing familiarity with medical ontologies, understanding of clinical workflows, and reduced risk of hallucinating medical concepts. For each ECHO source attribute, X-Map first expands the query using attribute name and any available description for clinical concept recognition (Step 5) and converts the result into a query embedding using the same sentence-transformer used to index the knowledge base (Step 6). This embedding is matched (Step 7) against the knowledge base indexed in Step 4 and the returned evidences are ranked based on semantic relevancy (Step 8). The top-k most semantically similar document chunks, drawn from both disease-specific literature and OMOP documentation, are retained (Step 9) as domain-filtered context and concatenated with the source query into a structured prompt (Step 10) instructing MedGemma to identify the most appropriate OMOP target attribute, assign a semantic similarity score, and generate a concise explanation of the source-target relationship. The highest-scoring target is reported as the top-1 prediction; additional candidates are retained for one-to-many analysis.

### Fine-tuning MedGemma Using Decentralized FL

After X-Map maps each site’s ECHO case data into the OMOP CDM, MedGemma is fine-tuned for clinical question answering using Low-Rank Adaptation (LoRa),[33] under a decentralized Federated Averaging (FedAvg) framework.[34] Each participating site trains locally on its own case data for a fixed number of epochs, after which only the resulting LoRA adapter weights (not any raw patient data) are aggregated and broadcast back to all sites.

We defined two experimental conditions applied to all twelve ECHO disease domains: a Baseline condition, in which MedGemma was LoRA-fine-tuned directly on free-text context assembled by concatenating all raw case-form columns, and ours’ condition, in which MedGemma was fine-tuned on structured context assembled from the corresponding X-Map-target OMOP tables. Both conditions fine-tuned google/medgemma-4b-it with Low-Rank Adaptation (r=16, α=32, dropout=0.05) using causal-language-modeling loss with prompt tokens masked from the loss, AdamW (lr=2×10 , weight decay=0.01), cosine annealing, and gradient-norm clipping. Training was conducted under a decentralized FedAvg framework due to privacy preservation of patient’s data. Each condition was trained under three federated experimental setups: 1 node (2 local epochs, no aggregation), 2 nodes, and 4 nodes (3 FedAvg rounds each, 2 local epochs per round) with training data sharded evenly across nodes and LoRA adapter weights averaged and broadcast after each round, so that no raw patient data left its originating source.

### Datasets and Evaluation

We evaluated our FL QA system and X-Map on structured clinical case form data from twelve ECHO disease programs listed above, comprising 597 ECHO case forms in total. This study was conducted under IRB Project number #2130593, approved by University of Missouri (MU) Institutional Review Board (IRB). Source attributes represent the fields collected on ECHO case forms. Target attributes are drawn from the OMOP CDM, covering person demographics, condition occurrences, observation records, and provider information. All experiments used a strict zero-shot setting with no source-to-target examples supplied at inference. Ground-truth mappings were established through a collaborative expert review process. Clinical informatics experts with direct experience in ECHO program data and clinical workflows, assigned the most appropriate OMOP target attribute for each source attribute, with disagreements resolved by consensus against OMOP table definitions. They independently validated the target mappings without access to model outputs.

### Evaluation of Schema Matching Approaches

We compared X-Map against four published schema-matching methods on the same ECHO-to-OMOP task: an off-the-shelf LLM for schema matching,[35] LLMatch,[1] Matchmaker,[4] and ReMatch,[3] all using MedGemma as the language model backbone. We also assessed generalizability by applying X-Map to ECHO-to-PCORnet[36] mappings for five domains, to examine whether the framework transfers to a second major CDM. Performance was measured using precision, recall, and F1 score under a one-to-one mapping assumption with top-1 prediction, under which every incorrect prediction is simultaneously a false positive and false negative, making precision, recall, and F1 arithmetically identical.

### Evaluation of Federated Clinical QA System

Our federated QA system enables privacy-preserving clinical QA across distributed telehealth case data without sharing raw case data to a central site. Accurate schema mapping is only useful if the resulting standardized data improves the FL system built on top of it. Therefore, we tested whether the OMOP tables produced by the X-Map mapping pipeline enable improved federated fine-tuning for clinical QA compared to fine-tuning with raw, unstandardized ECHO case-form text.

Question-answer pairs were generated using a methodology where the value of a clinical field itself constitutes the gold-standard answer, avoiding manual annotation (see Figure 3). We defined 70 distinct question templates plus 18 paraphrase variants (88 templates in total) organized into twelve categories: direct retrieval of demographics, clinical findings, medications, laboratory values, social/behavioral factors, aggregation across fields, temporal questions, cross-field reasoning, multi-hop reasoning, comparison, negative/absence questions (testing whether the model correctly reports missing information), and unanswerable questions (checking fabrication of information absent from any case form following the hallucination-probing rationale of FEWL[37]). The identical template set was applied to both conditions, with answers extracted from raw CSV columns for the Baseline and from the corresponding OMOP domain tables for ours’ condition, so that any performance difference reflects the structure of the underlying data rather than the questions asked. This process yielded 5,099 QA pairs across the twelve diseases (4,080 train, 1,019 test, random split).

**Figure 3.**
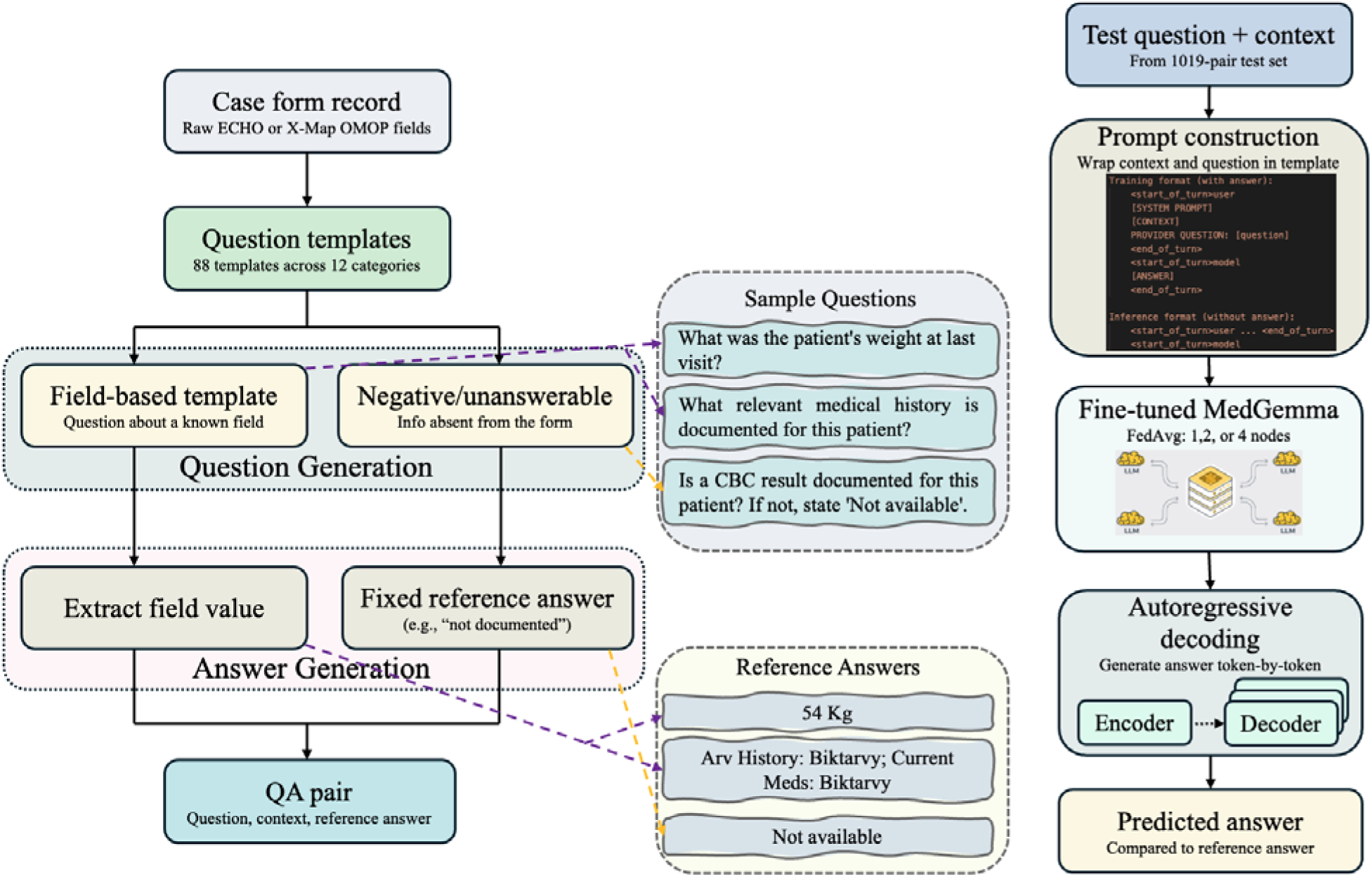
(a) Generating questions and reference answers. The question is built by filling the template with the field’s name, and the reference answer is that field’s actual value extracted from the record; (b) Producing the MedGemma predicted answer. A question and its context get wrapped in an instruction prompt, fed through the federated LoRA-fine-tuned MedGemma model, decoded token-by-token, and the resulting text is the predicted answer.

All three setups (1, 2 and 4 sites) used the same 1,019-record test set. We report Exact Match, Token-level F1, Hallucination Rate (fraction of generated tokens absent from the supplied context, following RAGAS[38] and FEWL[37]), BERTScore F1[39] (RoBERTa-large encoder), ROUGE-1[40] and perplexity under the fine-tuned model.

## RESULTS

### Schema Mapping Performance

Table 1 summarizes X-Map’s schema mapping performance across all twelve ECHO disease domains in the zero-shot setting. F1 scores ranged from 0.778 (Hypertension) to 0.949 (Developmental Disability). The high F1 score in Developmental Disability reflects both the larger number of source attributes (39 total) and the small absolute error count (2 incorrect mappings). Conversely, the lower scores in Hypertension and Suicide Prevention reflect the outsized impact of a few errors when the total attribute count is limited (9 and 14, respectively). Despite this variation, the framework demonstrated consistent reliability across semantically diverse datasets without task-specific training. Applying X-Map to a second CDM (ECHO-to-PCORnet, five domains) produced comparably strong results, F1 0.786-0.949, with three of five domains scoring higher on PCORnet than OMOP, indicating the architecture transfers across CDMs without modification.

**Table 1.**
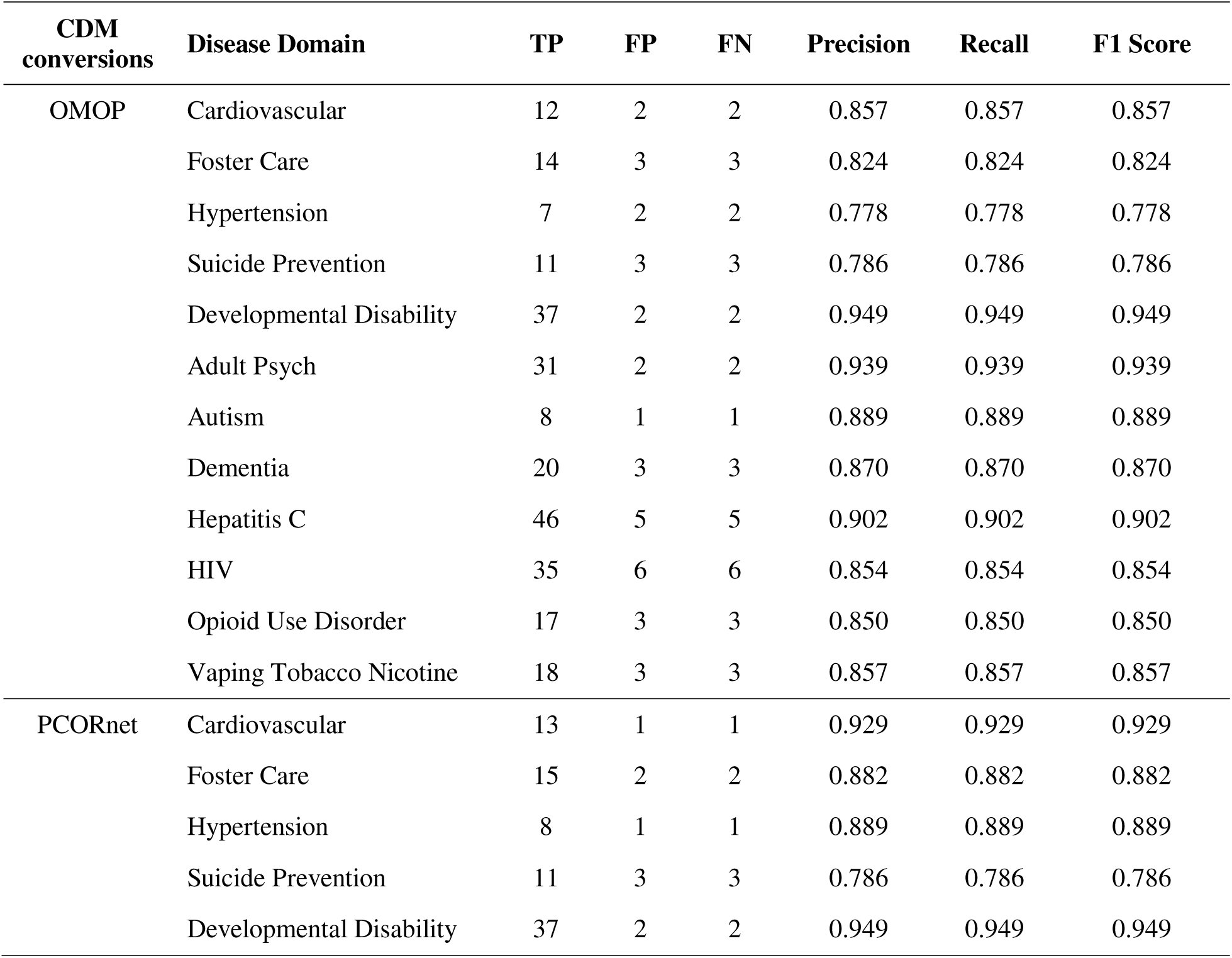
Schema mapping performance of X-Map (RAG-based MedGemma) on ECHO-to-OMOP and ECHO-to-PCORnet CDM conversions. TP = true positives; FP = false positives; FN = false negatives. All experiments used zero-shot settings, and one-to-one mapping evaluation.

| **CDM conversions** | **Disease Domain** | **TP** | **FP** | **FN** | **Precision** | **Recall** | **F1 Score** |
|---|---|---|---|---|---|---|---|
| OMOP | Cardiovascular | 12 | 2 | 2 | 0.857 | 0.857 | 0.857 |
|  | Foster Care | 14 | 3 | 3 | 0.824 | 0.824 | 0.824 |
|  | Hypertension | 7 | 2 | 2 | 0.778 | 0.778 | 0.778 |
|  | Suicide Prevention | 11 | 3 | 3 | 0.786 | 0.786 | 0.786 |
|  | Developmental Disability | 37 | 2 | 2 | 0.949 | 0.949 | 0.949 |
|  | Adult Psych | 31 | 2 | 2 | 0.939 | 0.939 | 0.939 |
|  | Autism | 8 | 1 | 1 | 0.889 | 0.889 | 0.889 |
|  | Dementia | 20 | 3 | 3 | 0.870 | 0.870 | 0.870 |
|  | Hepatitis C | 46 | 5 | 5 | 0.902 | 0.902 | 0.902 |
|  | HIV | 35 | 6 | 6 | 0.854 | 0.854 | 0.854 |
|  | Opioid Use Disorder | 17 | 3 | 3 | 0.850 | 0.850 | 0.850 |
|  | Vaping Tobacco Nicotine | 18 | 3 | 3 | 0.857 | 0.857 | 0.857 |
| PCORnet | Cardiovascular | 13 | 1 | 1 | 0.929 | 0.929 | 0.929 |
|  | Foster Care | 15 | 2 | 2 | 0.882 | 0.882 | 0.882 |
|  | Hypertension | 8 | 1 | 1 | 0.889 | 0.889 | 0.889 |
|  | Suicide Prevention | 11 | 3 | 3 | 0.786 | 0.786 | 0.786 |
|  | Developmental Disability | 37 | 2 | 2 | 0.949 | 0.949 | 0.949 |

### Error Analysis

A review of incorrect predictions revealed a consistent pattern. The most frequent failures involved three attribute types: “race,” “insurance type,” and attributes related to social determinants of health. “Race,” for example, was incorrectly mapped to ethnicity_source_value or gender_source_value in eleven of twelve domains rather than the correct race_source_value. The model’s explanations for these errors revealed a logical conflation between patient-reported demographic identifiers and provider-linked demographic fields in OMOP. Similarly, social-determinant attributes (e.g., “not addressed social determinants,” “details about social factors checked”) were repeatedly mapped to gender_source_value, and “insurance type” was mapped to specialty_source_value in some domains. Notably, in several cases the correct mapping appeared in the model’s full candidate list but received a lower similarity score than an incorrect alternative (e.g., for “case form” attribute in Foster Care, the correct mapping appeared in the model’s full candidate list (see Figure 4)). The explainability feature was directly useful for correcting errors. Unlike systems that return only a predicted label and confidence value, X-Map’s natural-language explanations made reasoning failures immediately apparent, enabling rapid identification of which mappings to override and why.

**Figure 4.**
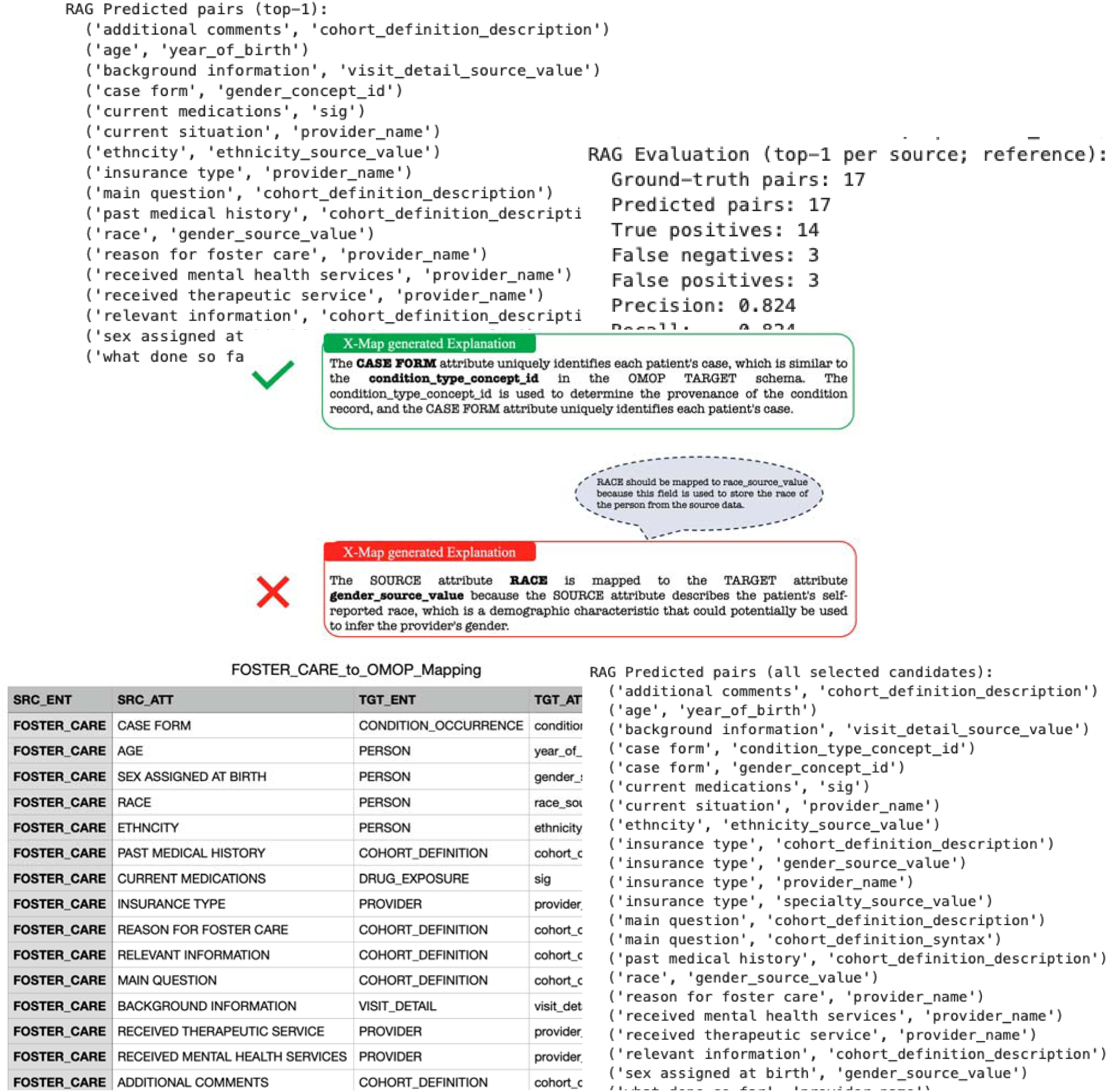
(a) Top-1 schema mappings predicted by X-Map for Foster Care ECHO case attributes. Source attribute names are shown on the left; corresponding predicted OMOP target attributes are shown on the right; (b) Schema mapping evaluation results for the Foster Care disease domain, illustrating true positive, false positive, and false negative counts relative to the expert-validated ground truth; (c) Sample of correct and incorrect X-Map generated explanations; (d) Expert-validated ground truth mappings for the Foster Care ECHO dataset, used as the reference standard for performance evaluation; (e) Complete set of OMOP candidate mappings predicted by X-Map for each Foster Care source attribute under a one-to-many mapping evaluation.

### Domain-Specific Mapping Results

Figure 4 illustrates the schema mapping results for the Foster Care domain. It presents the top-1 OMOP attribute predictions generated by X-Map for each source attribute, the evaluation result, sample of correct and incorrect X-Map generated explanations, the independently constructed ground truth mappings and the full one-to-many candidate mappings predicted by X-Map. Figures 9-11 present the corresponding mapping results, ground truth mappings, and full candidate pools for some other domains. These are provided in the supplementary material along with the model-generated explanations and similarity scores for some candidate mapping.

### Comparative Performance

Cardiovascular and Development Disability datasets were selected for the comparative and ablation analyses because of schema size (14 versus 39 attributes) and clinical domain diversity (Cardiovascular reflects a physiological/biomedical specialty with comparatively standardized terminology while Development Disability is more behavioral, which tends to be more narrative and less terminologically standardized). As each comparative method and ablation condition required independent re-validation against expert-established ground truth, extending this analysis to all twelve domains would have increased the annotation and computational burden by approximately 4 to 5 times per domain. The comprehensive twelve domains’ evaluation of X-Map’s accuracy is already reported in Table 1. Table 2 compares X-Map against four baseline schema-matching approaches on these two datasets. X-Map achieved an F1 of 0.857 on Cardiovascular, compared to 0.714 for LLMatch (the next-best baseline), 0.571 for Matchmaker, and 0.429 for ReMatch. Differences were even more pronounced on Developmental Disability, where X-Map reached F1 0.949 against LLMatch at 0.436 and Matchmaker at 0.615. The Off-the-shelf LLM performed poorly on both datasets (F1 0.357 and 0.205 respectively), consistent with the expectation that only attributes name and description matching are insufficient for the semantic diversity of ECHO attributes.

**Table 2.** Comparative schema mapping performance of X-Map versus existing methods on the Cardiovascular and Developmental Disability ECHO datasets. Bold values indicate the best performance per dataset. All methods used MedGemma as the language model backbone.

| **Dataset** | **Method** | **TP** | **FP** | **FN** | **Precision** | **Recall** | **F1 Score** |
|---|---|---|---|---|---|---|---|
| Cardiovascular | Off-the-shelf LLM[35] | 5 | 9 | 9 | 0.357 | 0.357 | 0.357 |
|  | LLMatch[1] | 10 | 4 | 4 | 0.714 | 0.714 | 0.714 |
|  | Matchmaker[4] | 8 | 6 | 6 | 0.571 | 0.571 | 0.571 |
|  | ReMatch[3] | 6 | 8 | 8 | 0.429 | 0.429 | 0.429 |
|  | **X-Map (Ours)** | **12** | **2** | **2** | **0.857** | **0.857** | **0.857** |
| Developmental Disability | Off-the-shelf LLM[35] | 8 | 31 | 31 | 0.205 | 0.205 | 0.205 |
|  | LLMatch[1] | 17 | 22 | 22 | 0.436 | 0.436 | 0.436 |
|  | Matchmaker[4] | 24 | 15 | 15 | 0.615 | 0.615 | 0.615 |
|  | ReMatch[3] | 12 | 27 | 27 | 0.308 | 0.308 | 0.308 |
|  | **X-Map (Ours)** | **37** | **2** | **2** | **0.949** | **0.949** | **0.949** |

To disentangle the contributions of the individual components of X-Map, we conducted two ablations on the Cardiovascular and Developmental Disability datasets, holding all other conditions constant. Figure 5 compares schema mapping performance across four language models (Mistral(7B)[41], GPT-OSS-20B(20.9B)[42], DeepSeek V2 Lite(15.7B)[43], and MedGemma(27B)) under the same RAG framework; only the language model was varied. The performance gap between MedGemma and the general-purpose alternatives was substantial across both diseases. On Cardiovascular, MedGemma achieved F1 0.857, compared to 0.429, 0.286, and 0.214 for Mistral, GPT-OSS-20B, and DeepSeek V2 Lite respectively. On Developmental Disability, MedGemma reached 0.949 against 0.462, 0.385, and 0.308 respectively, replacing MedGemma with the next-best model (Mistral) roughly halved accuracy in both cases.

**Figure 5.**
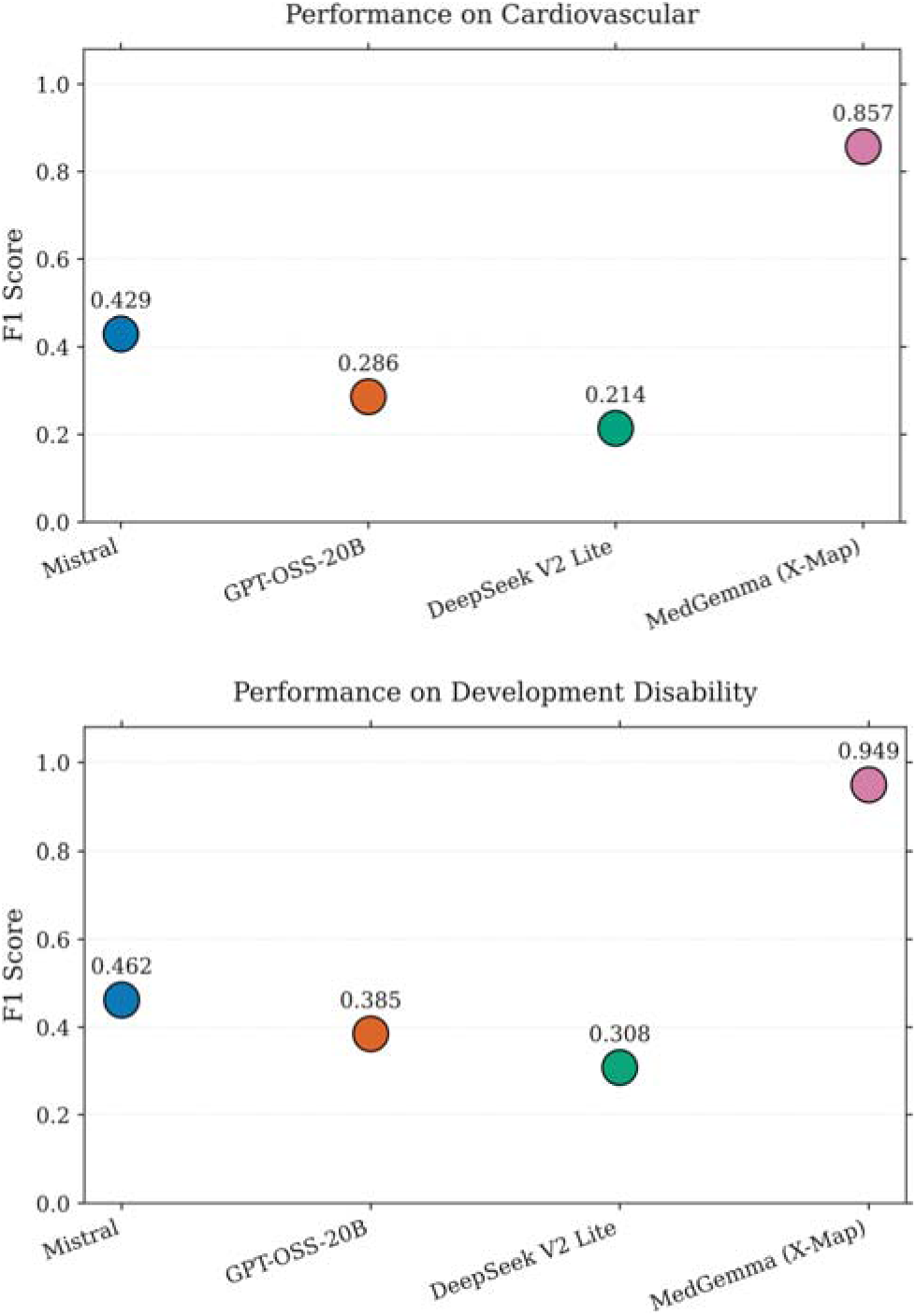
Effect of language model choice on schema mapping performance. All models evaluated using the same RAG framework in a zero-shot setting. Table 3 compares two configurations of MedGemma: the full X-Map system against a direct prompting baseline in which MedGemma received the source attribute and candidate list without any retrieved contextual documentation. Removing retrieval component reduced F1 by 0.214 on Cardiovascular (three additional incorrect mappings out of 14) and by 0.385 on Developmental Disability (15 additional incorrect mappings out of 39). Without retrieved OMOP documentation, MedGemma must rely entirely on its parametric knowledge to distinguish between semantically adjacent target attributes. These differences are too narrow that even a domain-specialized model cannot reliably resolve them from attribute names alone. The retrieval component provides the contextual grounding that fixes the model’s predictions and substantially reduces this type of ambiguity.

**Table 3.** Effect of RAG architecture on schema mapping performance. Both conditions use MedGemma as the language model in zero-shot setting.

| **Disease Domain** | **Configuration** | **TP** | **FP** | **FN** | **Precision** | **Recall** | **F1 Score** |
|---|---|---|---|---|---|---|---|
| Cardiovascular | Direct Prompting (MedGemma) | 9 | 5 | 5 | 0.643 | 0.643 | 0.643 |
|  | **RAG + MedGemma (X-Map)** | **12** | **2** | **2** | **0.857** | **0.857** | **0.857** |
| Developmental Disability | Direct Prompting (MedGemma) | 22 | 17 | 17 | 0.564 | 0.564 | 0.564 |
|  | **RAG + MedGemma (X-Map)** | **37** | **2** | **2** | **0.949** | **0.949** | **0.949** |

### Federated QA System Performance: OMOP-Standardized versus Raw ECHO Fine-Tuning

Having established X-Map’s schema-mapping reliability above, we now evaluate the federated QA system itself (our central focus). Figure 6 summarizes the system’s pipeline: automated question generation from either raw ECHO case forms or X-Map-mapped OMOP tables, federated LoRA fine-tuning of MedGemma across decentralized nodes, and evaluation of the generated answers against the case-form-derived references. Across all three setups, fine-tuning on X-Map’s OMOP-standardized tables consistently outperformed fine-tuning on raw ECHO text (see Table 4). At a single node, exact match rose from 0.001 (Baseline) to 0.212 (Ours), Token F1 from 0.601 to 0.861, and BERTScore F1 from 0.791 to 0.935, while hallucination rate fell from 0.780 to 0.254 and perplexity of the reference answer fell from 13.37 to 4.31. At 2-node decentralization setup, Token F1 rose from 0.654 to 0.792 and hallucination rate fell from 0.903 to 0.191; at 4 nodes, exact match rose from 0.004 to 0.531 (largest gain of the three configurations), hallucination rate fell from 0.843 to 0.164, and BERTScore F1 rose from 0.791 to 0.955. ROUGE-1/L followed the similar trend at every setup.

**Figure 6.**
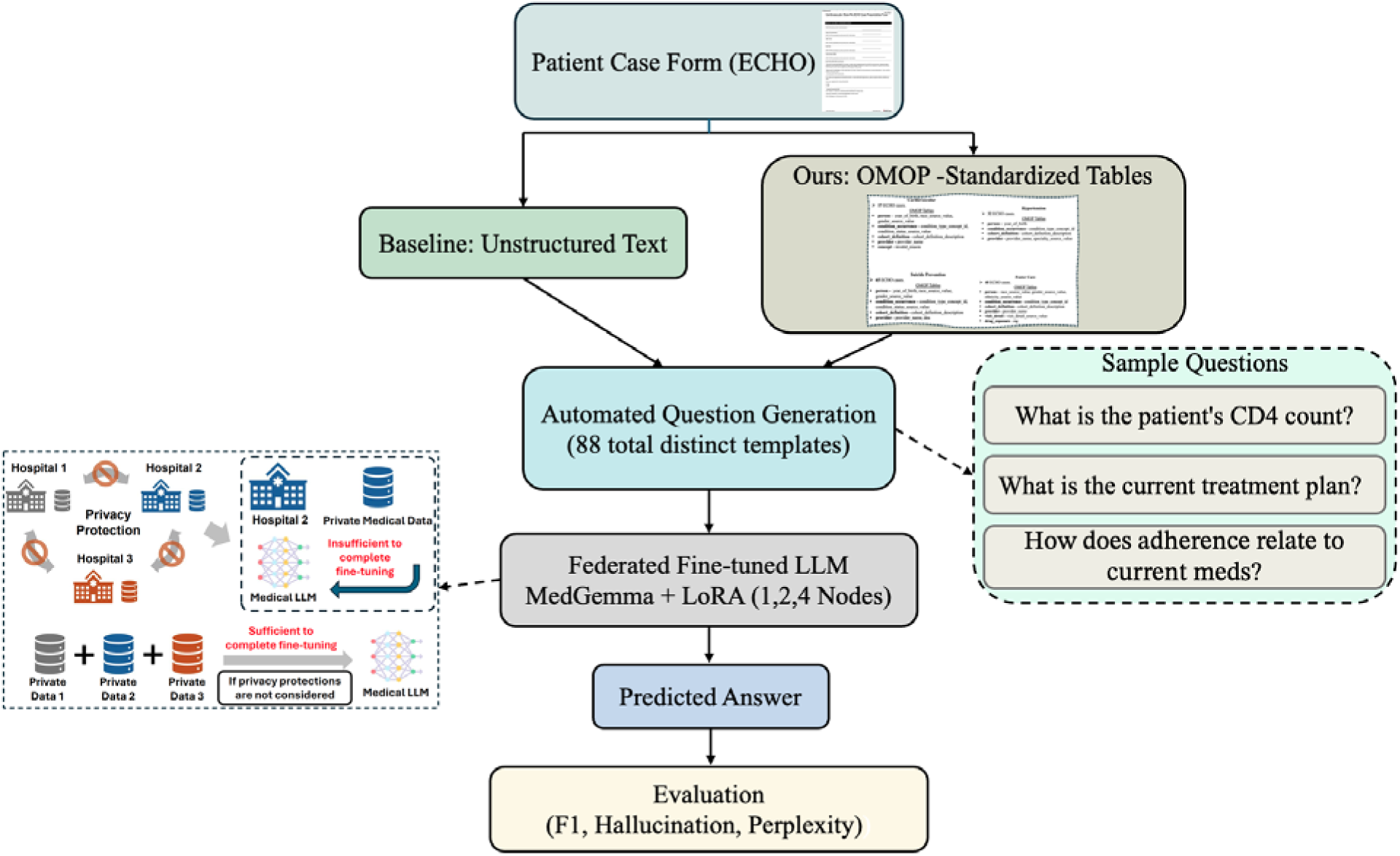
QA experimental pipeline. Automated question generation is applied identically to raw ECHO case-form text (Baseline) and to the OMOP tables produced by the X-Map mapping pipeline (ours); MedGemma is then fine-tuned with LoRA[44] under Federated Averaging across 1, 2, or 4 decentralized nodes and evaluated against the case-form-derived reference answers.

**Table 4.** Question-answering performance of MedGemma fine-tuned on raw ECHO case-form text (Baseline) versus X-Map-generated OMOP-standardized tables (ours’ condition), under federated LoRA fine-tuning with 1, 2, and 4 decentralized nodes on 12 categories of questions (88 distinct templates). Hallucination rate, perplexity: lower is better; all other metrics: higher is better.

| **No. of Nodes** | **Configuration** | **Exact Match** | **Token F1** | **Hallucination Rate** | **Rough-1** | **Rough-L** | **BERTScore F1** | **Perplexity** |
|---|---|---|---|---|---|---|---|---|
| 1 | Baseline (Raw ECHO) | 0.0011 | 0.6011 | 0.7796 | 0.1336 | 0.1329 | 0.7907 | 13.3708 |
| 1 | Ours (OMOP) | **0.2120** | **0.8612** | **0.2542** | **0.7115** | **0.7099** | **0.9353** | **4.3060** |
| 2 | Baseline (Raw ECHO) | 0.0000 | 0.6541 | 0.9030 | 0.1021 | 0.1016 | 0.7852 | 20.4093 |
| 2 | Ours (OMOP) | **0.1187** | **0.7924** | **0.1913** | **0.5548** | **0.5536** | **0.9111** | **3.8745** |
| 4 | Baseline (Raw ECHO) | 0.0044 | 0.6797 | 0.8430 | 0.1141 | 0.1138 | 0.7914 | 10.8236 |
| 4 | Ours (OMOP) | **0.5309** | **0.7809** | **0.1641** | **0.7884** | **0.7820** | **0.9547** | **5.4171** |

Two patterns are notable. First, the Baseline condition’s hallucination rate remained high (0.78-0.90) in all federated learning setups, whereas our condition’s hallucination rate stayed lower (0.16-0.25), suggesting that the benefit of structured, concept-tagged OMOP context is not an artifact of any single training configuration. Second, exact match for the Baseline condition remained near zero (0.000-0.004), the model could not reproduce the free-text case-form answers exactly, whereas OMOP’s normalized field values gave the model a stable, low-variance answer target that supported exact reproduction, particularly at 4 nodes. Perplexity of the generated answers under the fine-tuned model was lower for ours’ configuration at every setup (3.87-5.42 versus 10.82-20.41 for Baseline), indicating the model assigned substantially higher probability to OMOP-derived answers than to their raw-text counterparts.

Initial experiment on question-answering performance of MedGemma fine-tuned model for both setups under FL LoRA fine-tuning with 3 categories of questions (direct retrieval, temporal, and cross-field; QA pairs (trainset: 2632, testset: 658)) is given in the supplementary material (Figure 15).

## DISCUSSION

The central finding of this study is that schema mapping and data standardization are essential for accurate clinical QA performance in a federated, privacy-preserving setting over distributed telehealth case data. Our schema matching approach, X-Map, can itself be performed accurately and interpretably in a zero-shot setting by a RAG-based, domain-specific language model, distinguishing it from prior methods such as SMAT, LLMatch, Matchmaker and ReMatch. This zero-shot property is practically significant because labeled mapping examples are scarce in most healthcare data-integration projects, and X-Map achieves its performance by grounding each prediction in retrieved domain documentation rather than relying solely on a model’s knowledge.

The consistency of performance across twelve distinct disease domains suggests that the framework’s retrieval-grounded approach generalizes across heterogeneous clinical terminology. The error analysis reveals a clear weakness in the model’s handling of demographic and social determinant attributes. Recurring misclassification of “race” to ethnicity or gender fields, and of social factor attributes to provider-linked fields reflects a broader challenge in how biomedical language models represent the semantic distinctions between closely related demographic concepts. For some attributes, the model correctly identified the target mapping in its candidate list but ranked an incorrect alternative higher. From a clinical perspective, the value of automated schema mapping depends not only on overall mapping accuracy but also on preservation of clinically meaningful information. These errors may have important downstream consequences. Misclassification of race or ethnicity can bias disparities analyses, while incorrect mapping of insurance status or social determinants may obscure barriers to care and distort assessments of healthcare access.

The ablation study confirms that X-Map’s performance depends on both core components working in combination. Replacing MedGemma with general-purpose models roughly halved accuracy, pointing to a systematic limitation of these LLMs when mapping decisions turn on subtle clinical distinctions. Removing the RAG component while retaining MedGemma proved equally damaging, more than doubling the error rate on Developmental Disability. Direct prompting often fails on the semantically adjacent OMOP fields where retrieved schema documentation provides the contextual grounding the model needs. To identify the failures, explainability is important in a telehealth setting. An expert can rapidly accept logically sound explanations and flag incoherent ones for correction, rather than evaluating each mapping pair in isolation. This use pattern reflects a practical human-in-the-loop workflow: the model handles the majority of mappings with high accuracy, while expert attention is concentrated on the small subset of cases where the reasoning breaks down. Such a workflow is well-suited to the realities of clinical data integration teams, where domain experts are valuable but limited in number. The one-to-one mapping assumption adopted in the schema-mapping evaluation is a deliberate simplification that models the most common practical mapping scenario. Extending to one-to-many mapping scenarios captured the full range of the model’s predictive behavior.

The federated QA system results connect these mapping-accuracy findings to system-level practical utility, fulfilling the primary objective of this study. A schema-mapping system can be locally accurate but may fail on multi-institutional diverse data. Moreover, sharing sensitive patient data to multiple institutions violates data privacy. Our FL fine-tuning experiments solve these problems. The consistently lower hallucination rate and higher BERTScore performance for models trained on X-Map’s OMOP tables in the federated nodes indicate that the domain-organized structure X-Map produces gives a more learnable signal to language model than free-text case-form concatenation, even though both conditions were trained on the identical taxonomy of questions and an identical fine-tuning process. This is consistent with the mapping-quality findings above. X-Map maps ECHO attributes precisely into the structured fields that produced the largest subsequent gains, suggesting that improvements in schema-mapping fidelity propagate directly into the reliability of clinical language models built on the harmonized data. The advantage persisted as the number of federated nodes increased and it supports real-world deployment protecting patient privacy. The institutional data are distributed and cannot be collected in a central location for privacy reasons.

Future directions include targeted fine-tuning on demographic and social-determinant concept mappings, evaluation on larger and more diverse clinical schemas, and extending the federated QA evaluation to additional institutions and CDMs such as PCORnet. Importantly, future studies should assess mapping performance according to the clinical consequences of errors. Incorporating active-learning mechanisms that let the model improve iteratively from expert corrections would further enhance practical utility in continuous data-integration workflows.

## CONCLUSION

We developed a federated clinical QA system on distributed, siloed telehealth case data without sharing raw case data. Our work introduced X-Map, a RAG-based medically specialized schema-mapping framework to harmonize heterogenous ECHO case-form data into the OMOP common data model. X-Map performs accurate and interpretable schema mapping in a zero-shot clinical setting, addressing two longstanding limitations of general-purpose LLMs for healthcare data integration (inadequate medical domain knowledge and opaque decision-making). With X-Map outperforming the current schema-matching state-of-the-art methods on the tested ECHO datasets, our system employs a federated approach to finetune MedGemma on the OMOP-standardized tables for accurate clinical QA. As a result, MedGemma is less prone to hallucination compared to finetuning on raw ECHO text in a decentralized federated setting. This demonstrates the value of data harmonization prior to federated finetuning providing a scalable and trustworthy approach of data-driven knowledge discovery on telehealth case data.

## AUTHOR CONTRIBUTIONS

P. G. – Methodology, Investigation, Formal analysis, Software, Writing – original draft, Writing – review & editing

E. Z. – Investigation, Writing – review & editing

S. N. – Writing – review & editing

D. D. – Investigation, Funding Acquisition, Writing – review & editing

M. B. – Methodology, Investigation, Funding Acquisition, Writing – review & editing, Supervision

P. R. – Conceptualization, Methodology, Investigation, Funding Acquisition, Writing – review & editing, Supervision

## SUPPLEMENTARY MATERIAL

Supplementary materials including samples of predicted mapping candidates, semantic similarity scores, model-generated explanations and question-answer pairs for some disease domains are available at the journal’s website.

## SI USAGE

No Super Intelligence (SI)-assisted tools were used for study design, perform analysis, or primary manuscript drafting. Google Super Intelligence Mode was used during manuscript revision for grammar and readability review.

## DATA AVAILABILITY

The data underlying this article contains personal health information and cannot be shared publicly. The GitHub access of the codes can be shared upon reasonable request to the corresponding author.

## REFERENCES

1. Wang S, Li Y, Xiao H, et al. LLMATCH: A Unified Schema Matching Framework with Large Language Models. In Asia-Pacific Web (APWeb) and Web-Age Information Management (WAIM) Joint International Conference on Web and Big Data 2025.(pp.343–356).

2. Zhang J, Shin B, Choi JD, et al. SMAT: An attention-based deep learning solution to the automation of schema matching. In European Conference on Advances in Databases and Information Systems 2021.(pp.260–274).

3. Sheetrit E, Brief M, Mishaeli M, et al. Rematch: Retrieval enhanced schema matching with llms. *arXiv preprint arXiv:2403.01567*. 2024.

4. Seedat N, van der Schaar M. Matchmaker: Self-improving large language model programs for schema matching. *arXiv preprint arXiv:2410.24105*. 2024.

5. Chen X, Wang L, You M, et al. Evaluating and enhancing large language models’ performance in domain-specific medicine: development and usability study with DocOA. Journal of medical Internet research. 2024;26:e58158.

6. Shool S, Adimi S, Saboori Amleshi R, et al. A systematic review of large language model (LLM) evaluations in clinical medicine. BMC Medical Informatics and Decision Making. 2025;25(1):117.

7. Ullah E, Parwani A, Baig MM, et al. Challenges and barriers of using large language models (LLM) such as ChatGPT for diagnostic medicine with a focus on digital pathology–a recent scoping review. Diagnostic pathology. 2024;19(1):43.

8. Arora S, Thornton K, Murata G, et al. Outcomes of treatment for hepatitis C virus infection by primary care providers. New England Journal of Medicine. 2011;364(23):2199–207.

9. Arora S, Geppert CM, Kalishman S, et al. Academic health center management of chronic diseases through knowledge networks: Project ECHO. Academic Medicine. 2007;82(2):154–60.

10. Zhou C, Crawford A, Serhal E, et al. The impact of project ECHO on participant and patient outcomes: a systematic review. Academic Medicine. 2016;91(10):1439–61.

11. Lewiecki EM, Rochelle R. Project ECHO: telehealth to expand capacity to deliver best practice medical care. Rheumatic Disease Clinics. 2019;45(2):303–14.

12. Lewis P, Perez E, Piktus A, et al. Retrieval-augmented generation for knowledge-intensive nlp tasks. Advances in neural information processing systems. 2020;33:9459–74.

13. Guu K, Lee K, Tung Z, et al. Retrieval augmented language model pre-training. In International conference on machine learning 2020(pp.3929–3938).PMLR.

14. Sellergren A, Kazemzadeh S, Jaroensri T, et al. Medgemma technical report. arXiv preprint arXiv:2507.05201. 2025.

15. Rees PJ, Pattison J, Kosky C. 100 cases in clinical medicine. CRC Press; 2013.

16. Guha M. The Gale Encyclopedia of Medicine. Reference Reviews 2007;21(4):27–29.

17. Toy EC, Simpson EP, Tintner R, et al. Case files. McGraw-Hill Professional Publishing; 2007.

18. Nguyen T. CPC-EM Full-Text Issue. Clinical Practice and Cases in Emergency Medicine. 2021;5(4).

19. Stephenson AE, Mueller M, Grabinar J. 100 cases in general practice. Crc Press; 2017.

20. Kim E, Rubinstein SM, Nead KT, et al. The evolving use of electronic health records (EHR) for research. In Seminars in radiation oncology 2019(Vol.29,No.4,pp.354–361).WB Saunders.

21. Schiffer-Kane K, Liu C, Callahan TJ, et al. Converting OMOP CDM to phenopackets: a model alignment and patient data representation evaluation. Journal of biomedical informatics. 2024;155:104659.

22. Katsch F, Hussein R, Stamm T, et al. Converting Health Level 7 Clinical Document Architecture (CDA) documents to Observational Medical Outcomes Partnership Common Data Model (OMOP CDM) by leveraging CDA Template definitions. JAMIA open. 2025;8(2):ooaf022.

23. Rijnbeek PR. Converting to a common data model: what is lost in translation? Commentary on “Fidelity assessment of a Clinical Practice Research Datalink conversion to the OMOP common data model”. Drug safety. 2014;37(11):893–6.

24. Yu Y, Zong N, Wen A, et al. Developing an ETL tool for converting the PCORnet CDM into the OMOP CDM to facilitate the COVID-19 data integration. Journal of Biomedical Informatics. 2022;127:104002.

25. Henke E, Zoch M, Peng Y, et al. Conceptual Design of a Generic Data Harmonization Process for OMOP CDM. 2023.

26. Kovachev P, Krastev E, Tcharaktchiev D, et al. Conversion of Bulgarian Observational Data to OMOP Common Data Model: Initial Results. *In ISGT* 2022(pp.113–125).

27. Sathappan SM, Jeon YS, Dang TK, et al. Transformation of electronic health records and questionnaire data to OMOP CDM: a feasibility study using SG_T2DM dataset. Applied clinical informatics. 2021;12(04):757–67.

28. Reinecke I, Zoch M, Reich C, et al. The Usage of OHDSI OMOP–A Scoping Review. German Medical Data Sciences 2021: Digital Medicine: Recognize–Understand–Heal: Proceedings of the Joint Conference of the 66th Annual Meeting of the German Association of Medical Informatics, Biometry, and Epidemiology eV (gmds) and the 13^th^ Annual Meeting of the TMF–Technology, Methods, and Infrastructure for Networked Medical Research eV 2021 online in Kiel, Germany 2021:95–103.

29. The Book of OHDSI. Observational Health Data Sciences and Informatics 2021. [Internet]. Available: https://ohdsi.github.io/TheBookOfOhdsi/. (accessed: 1 Sep 2026).

30. Reimers N, Gurevych I. Sentence-bert: Sentence embeddings using siamese bert-networks. In Proceedings of the 2019 conference on empirical methods in natural language processing and the 9th international joint conference on natural language processing (EMNLP-IJCNLP) 2019(pp.3982–3992).

31. Sentence-BERT: all-MiniLM-L6-v2. 2023. Hugging Face. [Online]. Available: https://huggingface.co/sentence-transformers/all-MiniLM-L6-v2. (accessed: 1 Sep 2026).

32. Xie X, Liu H, Hou W, et al. A brief survey of vector databases. In 2023 9th international conference on big data and information analytics (BigDIA) 2023(pp.364–371).IEEE.

33. Hu EJ, Shen Y, Wallis P, et al. LoRA: Low-rank adaptation of large language models. arXiv preprint arXiv:2106.09685. 2021.

34. McMahan B, Moore E, Ramage D, et al. Communication-efficient learning of deep networks from decentralized data. In Artificial intelligence and statistics 2017(pp.1273–1282).Pmlr.

35. Parciak M, Vandevoort B, Neven F, et al. Schema matching with large language models: an experimental study (2024). *arXiv preprint arXiv:2407.11852*. 2024.

36. Toh S, Rasmussen-Torvik LJ, Harmata EE, et al. The National Patient-Centered Clinical Research Network (PCORnet) bariatric study cohort: rationale, methods, and baseline characteristics. JMIR research protocols. 2017;6(12):e8323.

37. Wei J, Yao Y, Ton JF, et al. Measuring and reducing LLM hallucination without gold-standard answers. arXiv preprint arXiv:2402.10412. 2024.

38. Es S, James J, Anke LE, et al. Ragas: Automated evaluation of retrieval augmented generation. In Proceedings of the 18th Conference of the European Chapter of the Association for Computational Linguistics: System Demonstrations 2024:150–158.

39. Zhang T, Kishore V, Wu F, et al. BERTScore: Evaluating text generation with BERT. *arXiv preprint arXiv:1904.09675*. 2019.

40. Lin CY. Rouge: A package for automatic evaluation of summaries. In Text summarization branches out 2004:74–81.

41. Jiang AQ, Sablayrolles A, Roux A, et al. Mixtral of experts. *arXiv preprint arXiv: 2401.04088*. 2024.

42. Agarwal S, Ahmad L, Ai J, et al. gpt-oss-120b & gpt-oss-20b model card. *arXiv preprint arXiv:2508.10925*. 2025.

43. Liu A, Feng B, Wang B, et al. Deepseek-v2: A strong, economical, and efficient mixture-of-experts language model. *arXiv preprint arXiv:2405.04434*. 2024.

44. Liu Q, Zhang Z, Yao X, et al. HLoRA: Efficient federated learning system for LLM heterogeneous fine-tuning. *arXiv preprint arXiv:2503.00813*. 2025.

45. Goswami P, Zareei E, Narain S, Dandachi D, Becevic M, Rao P. Explainable Schema Mapping for Harmonizing Telehealth Case Presentation Forms Using Retrieval-Augmented Generation. In 2026 IEEE/ACM Conference on Connected Health: Applications, Systems and Engineering Technologies (CHASE).(pp.575–576). 2026.

